# Cell Type-Stratified Genetic Mapping Identifies Cerebellar Targets in Psychiatric Disorders

**DOI:** 10.64898/2026.12.05.26369747

**Authors:** Zi-Feng Wei, Yi-Ting Huang, Jia-Pei Wuzhang

## Abstract

**Background:** Growing evidence links the cerebellum to psychiatric disorders. We aimed to identify candidate therapeutic targets by integrating genetic evidence across cerebellar cell types and tissues.

**Methods:** We integrated single-cell expression quantitative trait locus (sc-eQTL) data from 14 cerebellar cell types, GTEx v8 cis-eQTL data, and FinnGen genome-wide association study (GWAS) data for anxiety disorders (ANX), bipolar disorder (BD), depression (DEP), and schizophrenia (SCZ). Mendelian randomization (MR), summary-data-based MR (SMR), and colocalization were performed across 14 cell types and two GTEx cerebellar tissues. SMR across 47 other GTEx tissues excluded candidates with opposing associations passing screening. Follow-up included a phenome-wide association study (PheWAS), embryonic mouse expression mapping, compound screening, and molecular docking.

**Results:** Higher genetically predicted *KCNH7* expression in endothelial cells was associated with higher ANX risk. In granule cells, higher predicted *COLQ* and *ZNF778* expression was associated with higher and lower BD risk, respectively. For DEP, higher predicted *ASTN2* expression across nine cell types was associated with lower risk, whereas higher predicted *DYNC1I2* expression in granule cells was associated with higher risk. SCZ screening yielded no gene–cell type associations. Both GTEx cerebellar tissues supported the inverse *ASTN2*–DEP association, with no opposing associations passing cross-tissue screening. PheWAS identified no association with *ASTN2* coding variation at the predefined threshold. Embryonic mapping localized *Astn2* expression to specific developing brain regions. Compound screening prioritized curcumin, glibenclamide, and vorinostat.

**Conclusions:** Our findings provide genetic support for *ASTN2* as a candidate therapeutic target for DEP.

## 1. Introduction

Psychiatric disorders affected more than one billion people worldwide in 2023 and were the leading cause of years lived with disability (YLDs), accounting for 17.3% of the global total [1]. ANX, BD, DEP, and SCZ are major contributors to this burden.

Large-scale GWAS have identified numerous risk loci for these disorders [2–5]. Integration of GWAS findings with tissue-level eQTL resources has facilitated the prioritization of candidate effector genes and the assessment of gene expression–disorder associations [6].

The cerebellum contributes to cognitive and emotional processing [7]. Genetic studies have identified enrichment of ANX heritability in genes expressed in the cerebellum and associations between DEP risk and genetically predicted cerebellar gene expression [8, 9]. Cross-disorder analyses further implicated genes expressed in this region in BD, DEP and SCZ susceptibility [10]. However, bulk molecular profiles and tissue-level expression references provide limited resolution for assigning disease-associated genetic regulatory effects to specific cerebellar cell types.

Cellular heterogeneity encompasses differences in both gene expression and its genetic regulation [11]. A gene is expressed across multiple cell types, yet its expression is regulated by distinct genetic mechanisms in different cellular contexts. Sc-eQTL mapping integrates genotype data with single-cell transcriptomic profiles to characterize variant–expression associations within defined cell types. Comparison of these associations across cell types reveals shared regulatory effects and cell-type-specific differences in effect magnitude or direction that are obscured by tissue-level aggregation [12]. Brain sc-eQTL studies have identified distinct regulatory signals for the same gene across different cell types [13, 14]. In the cerebellum, integrating sc-eQTL maps with psychiatric GWAS identifies cell-type-specific candidate effector genes and clarifies the cellular contexts underlying disease-associated genetic regulation.

Observational studies are susceptible to confounding and reverse causation. In contrast, MR and SMR use expression-associated genetic variants as instrumental variables (IVs) to assess the potential effects of gene expression on disease risk under the IV assumptions. Bayesian colocalization analysis further evaluates whether regional eQTL and GWAS association patterns support a shared causal variant. Applied to cerebellar sc-eQTL data, this integrated framework prioritizes candidate genes and their associated cell types, providing specific gene–cell type–disorder hypotheses for functional investigation.

## 2. Methods

### 2.1. Study design

The study workflow is presented in Fig. 1. Sc-eQTL data from 14 cerebellar cortex cell types were integrated with GWAS summary statistics for four psychiatric disorders. MR and SMR were performed to evaluate causal associations between gene expression and disease risk. Colocalization was subsequently used to examine regional eQTL and GWAS association patterns for evidence of a shared causal variant. To assess tissue-level evidence, MR, SMR, and colocalization were conducted using cis-eQTL data from the GTEx v8 Cerebellum and Cerebellar Hemisphere [15]. SMR was subsequently extended to the remaining 47 GTEx v8 tissues to examine the concordance of gene expression–disease effect directions across tissues. PheWAS and mouse tissue expression analyses were also performed, followed by druggability evaluation.

**Fig. 1.**
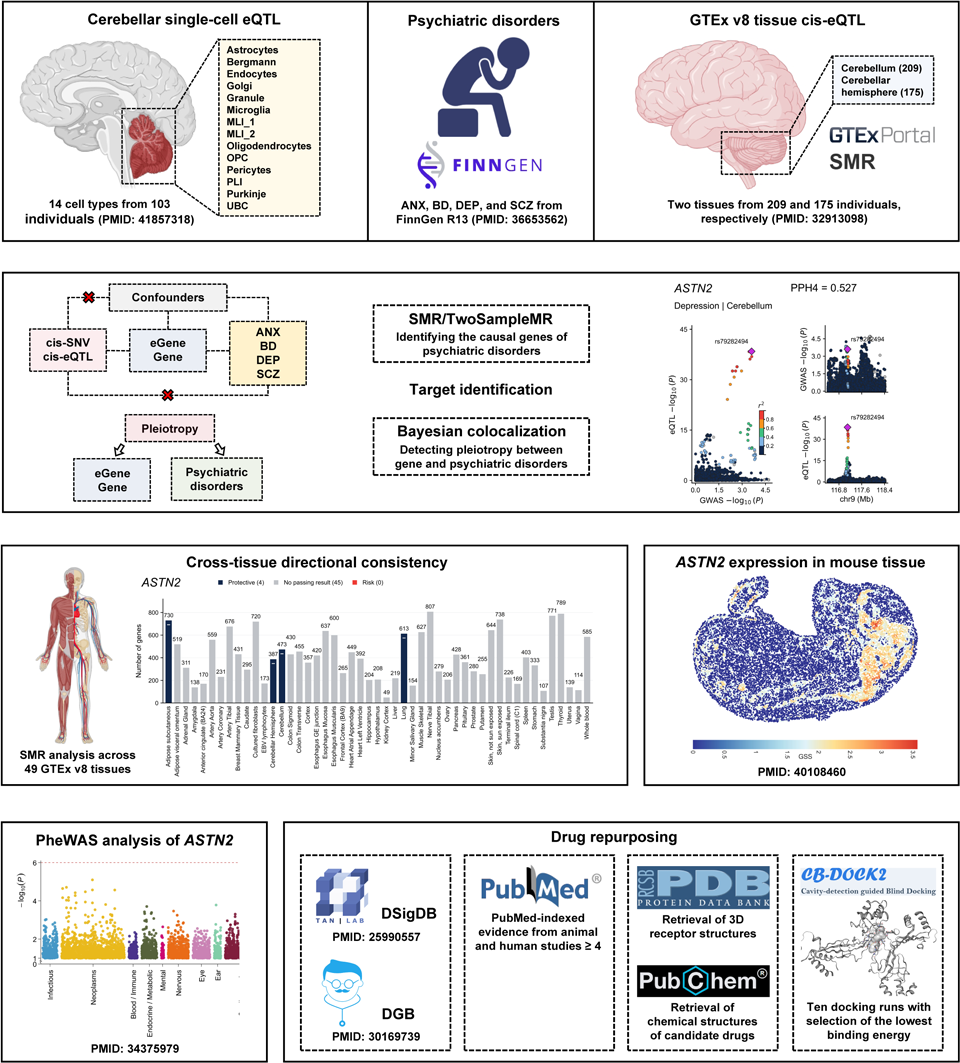
The flowchart of the study.

This study was reported in accordance with the STROBE-MR guidelines [16]. MR relies on three core assumptions: (1) the genetic variants used as IVs are strongly associated with the exposure; (2) the IVs are independent of confounders of the exposure–outcome association; and (3) the IVs affect the outcome exclusively through the exposure.

### 2.2. Data sources

Sc-eQTL data were obtained for 14 cell types in the cerebellar cortex of 103 individuals of European ancestry. The cell types included astrocytes, Bergmann glia, endocytes, Golgi cells, granule cells, microglia, molecular layer interneuron 1 (MLI_1), molecular layer interneuron 2 (MLI_2), oligodendrocytes, oligodendrocyte progenitor cells (OPCs), pericytes, Purkinje cells, Purkinje layer interneurons (PLIs), and unipolar brush cells (UBCs) [17].

Cis-eQTL data were obtained from GTEx v8 for the Cerebellum (209 individuals) and Cerebellar Hemisphere (175 individuals) [15]. GTEx v8 cis-eQTL summary data formatted for SMR analysis across 49 tissues were obtained from the SMR data resource (https://yanglab.westlake.edu.cn/).

Genome-wide association study (GWAS) summary statistics were obtained from FinnGen R13 (https://www.finngen.fi/en) for four psychiatric disorders: ANX (38,032 cases and 441,712 controls), BD (9,221 cases and 432,672 controls), DEP (61,203 cases and 432,672 controls), and SCZ (7,312 cases and 484,297 controls) [18].

Chemical structures of candidate compounds were retrieved from PubChem (https://pubchem.ncbi.nlm.nih.gov/), while the 3D structure of the target protein was obtained from the Protein Data Bank (PDB; https://www.rcsb.org/).

All analyses were based on publicly available data. Details of the data sources are provided in Supplementary Table 1.

### 2.3. Selection of IVs

IVs were selected as follows. First, SNPs with existing rsIDs in the original data were retained, while SNPs lacking rsIDs were matched to the 1000 Genomes European reference panel based on chromosomal position and allele information to identify the corresponding rsIDs. SNPs associated with gene expression at *P* < 5 × 10^-8^ were then selected. LD clumping was performed using PLINK (r² = 0.001, kb = 10,000) to reduce LD among selected SNPs. Variants within the major histocompatibility complex (MHC) region were excluded given its extensive and complex LD structure, which complicates the identification of independent genetic instruments [19]. During allele harmonization, palindromic SNPs with ambiguous effect allele alignment between the exposure and outcome datasets were excluded based on allele frequency information. Finally, the *F*-statistic was calculated for each SNP, and SNPs with F < 10 were excluded to reduce weak instrument bias.

### 2.4. Sc-eQTL MR analysis

MR analyses were performed using the TwoSampleMR package to evaluate the causal effects of cerebellar cell-type-specific gene expression on four psychiatric disorders. For eGenes with a single eligible instrumental SNP, causal effects were estimated using the Wald ratio method. When two or more independent instrumental SNPs were available, the inverse-variance weighted (IVW) method was used to obtain an overall effect estimate. A statistical threshold of *P*_MR_ < 5 × 10^-3^ was applied.

Where sufficient independent instrumental SNPs were available, Cochran’s Q test was used to assess heterogeneity, while the MR-Egger intercept and MR-PRESSO were applied to investigate horizontal pleiotropy. *P* < 0.05 was considered indicative of heterogeneity or horizontal pleiotropy in the corresponding tests. Leave-one-out analyses evaluated the influence of individual SNPs, and Steiger tests assessed effect direction when the required data were available.

### 2.5. Sc-eQTL SMR analysis

SMR was used to evaluate associations between gene expression across cerebellar cell types and disease risk. Publicly available cell-type-specific eQTL summary statistics were converted into BESD format using the --make-besd function in SMR v1.3.1 and custom scripts, with gene and variant annotations supplemented using Ensembl GRCh38 resources [6]. The resulting eQTL datasets were then integrated with disease GWAS summary statistics. For each gene, the top cis-eQTL was selected as the IV for SMR analysis, while the HEIDI test was used to assess heterogeneity indicative of distinct causal variants in LD. Genes with *P*_SMR_ < 5 × 10^-3^, *P*_HEIDI_ > 0.05, and concordant effect directions between SMR and MR within the same cell type–disorder pair were retained as candidate genes.

### 2.6. Sc-eQTL colocalization analysis

Bayesian colocalization was performed using the coloc R package to assess whether gene expression and psychiatric disorder risk shared a causal genetic variant. For each gene–cell type combination identified by both MR and SMR, cis-eQTL variants within ±1,000 kb of the gene boundaries were included in the analysis. Five hypotheses were evaluated: H0, no association with either trait; H1, association with gene expression only; H2, association with the psychiatric disorder only; H3, associations with both traits driven by distinct causal variants; and H4, associations with both traits driven by a shared causal variant. Associations with PP.H4 > 0.50 were considered to have suggestive evidence of colocalization.

### 2.7. Tissue-level validation

To evaluate the consistency of candidate gene associations between the cell and tissue levels, cis-eQTL data from the Cerebellum and Cerebellar Hemisphere in GTEx v8 were obtained. IV selection for MR followed the same criteria described above, while preprocessed BESD files were obtained from the Yang Lab data resource.

Candidate genes identified at the cell level were further evaluated using MR, SMR, and colocalization. Tissue-level support required *P*_MR_ < 5 × 10^-3^, *P*_SMR_ < 5 × 10^-3^, *P*_HEIDI_ > 0.05, PP.H4 > 0.50, concordant effect directions between MR and SMR, and effect-direction consistency with the corresponding cell-level gene–disorder association.

### 2.8. Cross-tissue directional consistency assessment

SMR analyses were extended to the remaining 47 GTEx v8 tissues to assess candidate gene–disease association directions beyond the cerebellum. Associations with *P_SMR_* < 0.05 and *P_HEIDI_*> 0.05 were considered informative. Concordant directions were regarded as supportive evidence, whereas associations not satisfying both thresholds were considered inconclusive. Candidate gene–disorder associations were excluded if any informative association exhibited an effect direction opposite to that observed in the cerebellar analyses.

### 2.9. Mouse tissue expression analysis

Mouse embryonic spatial transcriptomic data from the gsMap resource were used to characterize the spatial distribution of candidate gene expression across tissues [20]. The E16.5 mouse sagittal section contained annotations for 25 tissues, and gene specificity scores (GSSs) were used to assess the relative expression specificity of candidate genes at individual spatial locations.

### 2.10. PheWAS analysis

Phenome-wide associations of candidate genes were assessed using the AstraZeneca PheWAS Portal (https://azphewas.com/), a public repository of gene–phenotype associations derived from UK Biobank sequencing and phenotype data [21]. Candidate genes were queried individually, with *P* < 1 × 10^-6^ considered suggestive and *P* < 1 × 10^-8^ considered significant.

### 2.11. Druggability evaluation

Druggability evaluation was performed for prioritized candidate genes. DSigDB (https://dsigdb.tanlab.org/DSigDBv1.0/) and DGB (https://maayanlab.cloud/DGB/) were queried to identify compounds associated with gene expression changes opposite to the disease-associated direction inferred from the genetic analyses [22, 23].

Compounds supported by ≥ 4 PubMed-indexed studies providing experimental evidence at the animal or human level were prioritized. Each ligand–protein pair underwent ten docking runs using CB-Dock2 (https://cadd.labshare.cn/cb-dock2/index.php), and the lowest Vina score was retained, with values < −5 kcal/mol considered favorable docking scores.

## 3. Results

### 3.1. Cell-level convergent genetic evidence

Thirteen gene–cell type–disorder associations involving five genes across ANX, BD, and DEP satisfied the prespecified criteria for cell-level MR, SMR, and colocalization. No candidate gene was identified for SCZ at the cell level. All 13 MR estimates were derived from a single eligible instrumental SNP using the Wald ratio method, precluding conventional multi-SNP sensitivity analyses (Supplementary Table 2). Forest plots of the MR and SMR estimates and colocalization plots are presented in Fig. 2A and Fig. 2B–N, respectively. Venn diagrams show the overlap between genes identified by MR and SMR (Fig. 2O, P).

**Fig. 2.**
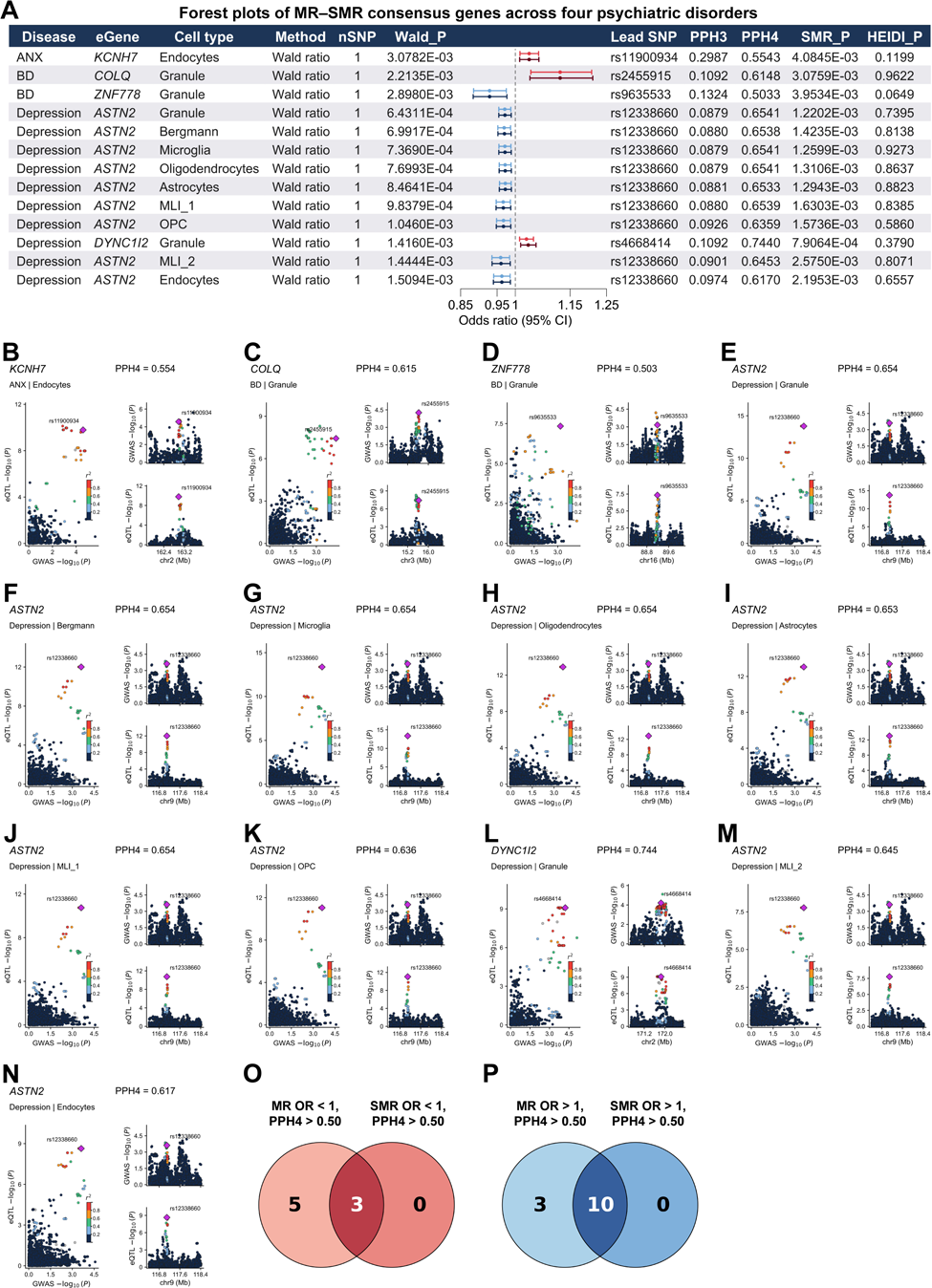
Cerebellar cell-type associations with psychiatric disorders. (A) Forest plot presenting MR, SMR, and colocalization results. (B–N) Regional colocalization plots. (O, P) Venn diagrams illustrating the overlap between MR and SMR results for risk (OR > 1) and protective (OR < 1) associations, respectively.

For ANX, higher genetically predicted *KCNH7* expression in endothelial cells was associated with higher ANX risk (*P_MR_* = 3.08 × 10^-3^, *P_SMR_* = 4.08 × 10^-3^, *P_HEIDI_* = 0.1199, PP.H4 = 0.5543).

In BD, two genes exhibited opposing associations with disease risk in granule cells. Higher *COLQ* expression was associated with higher BD risk (*P_MR_* = 2.21 × 10^-3^, *P_SMR_* = 3.08 × 10^-3^, *P_HEIDI_* = 0.9622, PP.H4 = 0.6148), whereas higher *ZNF778* expression was associated with lower BD risk (*P_MR_* = 2.90 × 10^-3^, *P_SMR_* = 3.95 × 10^-3^, *P_HEIDI_* = 0.0649, PP.H4 = 0.5033). DEP accounted for ten combinations involving *ASTN2* and *DYNC1I2*. Higher genetically predicted *ASTN2* expression was consistently associated with lower DEP risk across nine cerebellar cell types. These included granule cells (*P_MR_* = 6.43 × 10^-4^, *P_SMR_* = 1.22 × 10^-3^, *P_HEIDI_* = 0.7395, PP.H4 = 0.6541), Bergmann glia (*P_MR_* = 6.99 × 10^-4^, *P_SMR_* = 1.42 × 10^-3^, *P_HEIDI_* = 0.8138, PP.H4 = 0.6538), and microglia (*P_MR_* = 7.37 × 10^-4^, *P_SMR_* = 1.26 × 10^-3^, *P_HEIDI_* = 0.9273, PP.H4 = 0.6541). Consistent associations were also identified in oligodendrocytes (*P_MR_* = 7.70 × 10^-4^, *P_SMR_* = 1.31 × 10^-3^, *P_HEIDI_* = 0.8637, PP.H4 = 0.6541), astrocytes (*P_MR_* = 8.46 × 10^-4^, *P_SMR_* = 1.29 × 10^-3^, *P_HEIDI_* = 0.8823, PP.H4 = 0.6533), MLI_1 (*P_MR_* = 9.84 × 10^-4^, *P_SMR_* = 1.63 × 10^-3^, *P_HEIDI_* = 0.8385, PP.H4 = 0.6539), OPCs (*P_MR_* = 1.05 × 10^-3^, *P_SMR_* = 1.57 × 10^-3^, *P_HEIDI_* = 0.5860, PP.H4 = 0.6359), MLI_2 (*P_MR_* = 1.44 × 10^-3^, *P_SMR_* = 2.58 × 10^-3^, *P_HEIDI_* = 0.8071, PP.H4 = 0.6453), and endothelial cells (*P_MR_* = 1.51 × 10^-3^, *P_SMR_* = 2.20 × 10^-3^, *P_HEIDI_* = 0.6557, PP.H4 = 0.6170). All nine *ASTN2* combinations shared the lead SNP rs12338660. In contrast, higher *DYNC1I2* expression in granule cells was associated with higher DEP risk (*P_MR_* = 1.42 × 10^-3^, *P_SMR_* = 7.91 × 10^-4^, *P_HEIDI_* = 0.3790, PP.H4 = 0.7440).

### 3.2. Tissue-level convergent genetic evidence

Among the five genes identified at the cell level, *ASTN2* and *COLQ* satisfied the prespecified MR and SMR criteria and exhibited suggestive evidence of colocalization in both GTEx v8 cerebellar tissues (Supplementary Table 3; Fig. 3A–E). Higher genetically predicted *ASTN2* expression was associated with lower DEP risk in the Cerebellum (*P_MR_* = 2.76 × 10^-4^, *P_SMR_*= 4.59 × 10^-4^, *P_HEIDI_*= 0.2722, PP.H4 = 0.5266) and Cerebellar Hemisphere (*P_MR_* = 3.62 × 10^-4^, *P_SMR_* = 6.56 × 10^-4^, *P_HEIDI_* = 0.2744, PP.H4 = 0.5235). Higher genetically predicted *COLQ* expression was associated with higher BD risk in the Cerebellum (*P_MR_* = 5.98 × 10^-4^, *P_SMR_* = 1.05 × 10^-3^, *P_HEIDI_* = 0.5672, PP.H4 = 0.5450) and Cerebellar Hemisphere (*P_MR_* = 5.98 × 10^-4^, *P_SMR_* = 1.24 × 10^-3^, *P_HEIDI_* = 0.6765, PP.H4 = 0.6553). The Wald ratio estimates were based on a single instrumental SNP in each tissue: rs79282494 in the Cerebellum and rs12683490 in the Cerebellar Hemisphere for *ASTN2*, and rs989682 in both tissues for *COLQ*. The directions of both associations were consistent with those observed across nine cerebellar cell types for *ASTN2* and in granule cells for *COLQ*.

**Fig. 3.**
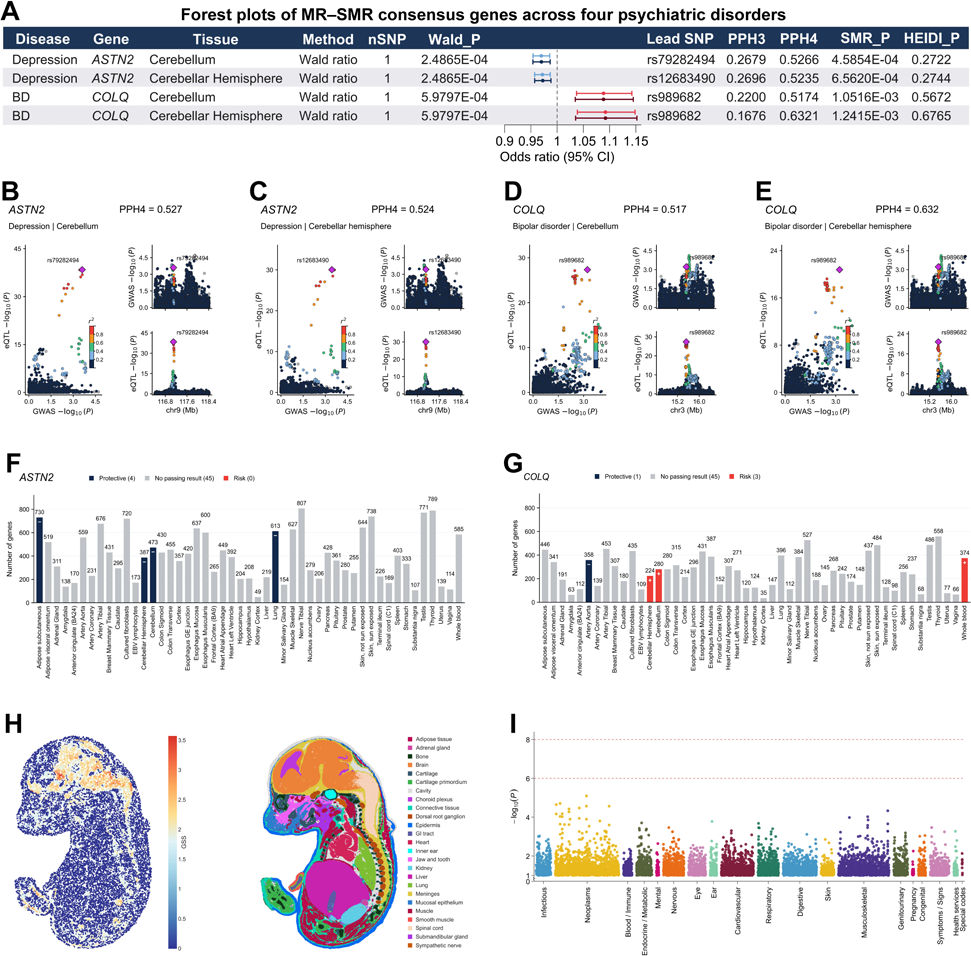
Tissue-level and phenome-wide analyses of *ASTN2*. (A) Forest plot presenting tissue-level MR, SMR, and colocalization results. (B–E) Regional colocalization plots. (F, G) Cross-tissue SMR analysis of *ASTN2* and *COLQ* across 49 GTEx tissues. Blue indicates protective associations, gray indicates non-significant associations, and red indicates risk associations. (H) *Astn2* expression specificity and tissue annotations in an E16.5 mouse embryo. (I) PheWAS results for *ASTN2*.

### 3.3. Cross-tissue SMR evidence

SMR analyses across the remaining 47 GTEx v8 tissues identified two *ASTN2*–DEP associations satisfying the prespecified criteria, in Adipose Subcutaneous (*P_SMR_* = 3.69 × 10^-3^, *P_HEIDI_* = 0.6871) and Lung (*P_SMR_* = 6.25 × 10^-3^, *P_HEIDI_* = 0.7605). Higher genetically predicted *ASTN2* expression was associated with lower DEP risk in both tissues, consistent with the cerebellar findings. The other 45 tissues yielded no informative associations, and no association with an opposing effect direction satisfied the screening criteria (Fig. 3F; Supplementary Table 4). The *COLQ*–BD association was excluded based on the opposing estimate in Artery Aorta. Higher genetically predicted *COLQ* expression was associated with lower BD risk in Artery Aorta and higher BD risk in the Cerebellum, Cerebellar Hemisphere, and Whole Blood (Fig. 3G).

### 3.4. Spatial distribution of Astn2 in mouse tissues

Spatial mapping of *Astn2* GSS in the E16.5 mouse embryo revealed a heterogeneous tissue distribution, with concentrated signals in parts of the developing brain and scattered signals in other tissues (Fig. 3H).

### 3.5. PheWAS results

No associations were identified for *ASTN2* at the predefined threshold of *P* < 1 × 10^-6^ across the phenotypes examined (Fig. 3I; Supplementary Table 5).

### 3.6. Drug repurposing candidates for ASTN2

Drug repurposing assessment prioritized three compounds for *ASTN2*: curcumin, glibenclamide, and vorinostat (SAHA) [24–35]. Molecular docking yielded minimum Vina scores of −7.8, −9.5, and −7.0 kcal/mol for curcumin, glibenclamide, and vorinostat, respectively (Fig. 4A, C, E). All three compounds had Vina scores below the prespecified threshold of −5 kcal/mol. PubMed-indexed evidence included human clinical studies of curcumin and animal studies of glibenclamide and vorinostat (Fig. 4B, D, F).

**Fig. 4.**
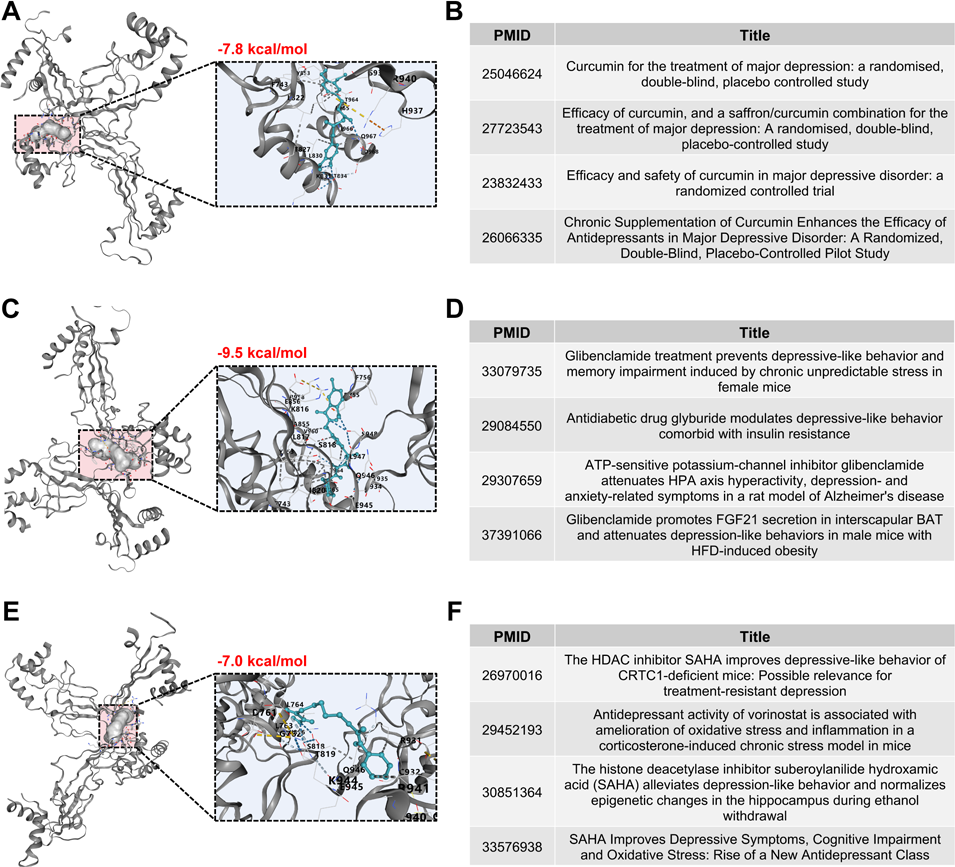
Exploratory compound screening for *ASTN2*. (A, C, E) Predicted docking poses and Vina scores for curcumin, glibenclamide, and vorinostat, respectively. (B, D, F) Published studies of each compound in relation to depression or depression-like behavior.

## 4. Discussion

By integrating cerebellar sc-eQTL data with GWAS data for four psychiatric disorders, we identified 13 gene–cell type–disease associations involving five genes at a prespecified threshold of *P* < 5 × 10^-3^. For DEP, higher genetically predicted *ASTN2* expression was associated with lower risk across nine cerebellar cell types. This inverse association was also observed in GTEx Cerebellum and Cerebellar Hemisphere. In contrast, higher genetically predicted *DYNC1I2* expression in granule cells was associated with increased DEP risk. For ANX, higher genetically predicted *KCNH7* expression in endothelial cells was associated with increased risk. For BD, higher genetically predicted *COLQ* expression in granule cells was associated with increased risk, whereas *ZNF778* expression in the same cell type exhibited an inverse association. No association for SCZ met the prespecified criteria.

We retained associations satisfying the prespecified thresholds for MR and SMR with concordant effect directions. Both analyses used variant-specific ratio estimates derived from the same eQTL and GWAS summary data. SMR used the top eligible cis-eQTL, while MR combined ratio estimates when multiple instruments were available. Additional instruments could influence the pooled MR estimate when they carried appreciable weight. The HEIDI test assessed heterogeneity in ratio estimates across selected cis-variants to evaluate whether the expression and disease signals could arise from distinct variants in linkage disequilibrium. Colocalization compared the evidence for distinct causal variants with that for a shared causal variant.

Several cell types implicated by the *ASTN2* associations have been studied in relation to DEP or affective processing. An imaging–transcriptomic study linked the regional gray matter pattern of a DEP subtype to genes preferentially expressed in cerebellar granule cells. Functional enrichment analyses implicated chromatin organization, epigenetic regulation, and calcium and MAPK signaling [36]. In mice, cerebellar molecular layer interneurons encoded learned cue valence and adapted their responses when odor–reward contingencies were reversed [37]. MLI_1 and MLI_2 belong to this cell class. A postmortem study of cerebellar crus I from individuals with DEP who died by suicide found a higher density of ALDH1L1-positive astrocytes in the Purkinje cell layer, which contains Bergmann glia. *GJA1* transcript signals were lower in both the Purkinje and granule cell layers [38]. In the prefrontal cortex, human single-nucleus transcriptomic analyses identified DEP-associated expression changes in oligodendrocyte precursor cells, astrocytes and microglia. The cell populations that contributed most to differential expression differed between men and women [39]. In stress-susceptible mice, a mature oligodendrocyte subpopulation had an MHCII-related immune signature. Cross-species integration of single-nucleus RNA sequencing data found that a subset of mouse oligodendrocytes clustered with immune-like oligodendrocytes from individuals with DEP [40]. In male mice, complement C3-dependent microglial responses were linked to stress-induced synapse loss in the medial prefrontal cortex and to anhedonia-like behavior [41]. Reducing prefrontal endothelial claudin-5 increased stress susceptibility in female mice. Postmortem ventromedial prefrontal tissue from women with DEP who died by suicide had lower *CLDN5* mRNA levels and altered vascular morphology [42].

Earlier genetic studies implicated *ASTN2* in DEP at the variant and gene levels. Our analysis examined associations between DEP risk and genetically predicted *ASTN2* expression in specific cerebellar cell types. In a GWAS of DEP, rs7856424 within *ASTN2* reached genome-wide significance [43]. A subsequent Psychiatric Genomics Consortium analysis found a significant gene-level association between *ASTN2* and DEP [44]. Separate MAGMA analyses also associated *ASTN2* with DEP and migraine [45]. At the *ASTN2* locus, rs144850429-T was associated with higher odds of anhedonia and lower *ASTN2* expression in tibial nerve [46]. In our cerebellar cell-type and tissue analyses, higher genetically predicted *ASTN2* expression was associated with lower DEP risk. In cultured mouse cerebellar granule cells, overexpressing *ASTN2* increased neuroligin-1 internalization and reduced its abundance at the cell surface [47]. In mice with global *Astn2* deletion, cerebellar ASTN1 protein levels increased while *Astn1* transcript levels remained stable [48]. Parallel-fiber stimulation also evoked larger excitatory postsynaptic currents in Purkinje cells in this knockout model [48]. The inverse association between genetically predicted *ASTN2* expression and depression risk across nine cerebellar cell types supports *ASTN2* as a candidate gene for depression. The role of *ASTN2* in synaptic protein trafficking provides a biological context for this association.

Exploratory SMR analyses also found associations in subcutaneous adipose tissue and lung, in the same direction as in the cerebellum. Spatial mapping in embryonic mice detected concentrated *Astn2* expression signals in parts of the developing brain and scattered signals elsewhere. No associations passed the prespecified threshold in the PheWAS of *ASTN2* coding variation. The compound screen targeted increases in *ASTN2* expression, the direction associated with lower DEP risk. The screen identified curcumin, glibenclamide and vorinostat, and molecular docking provided predicted binding poses for each compound with the *ASTN2* protein. Curcumin has been evaluated in randomized trials in patients with DEP, and studies of glibenclamide and vorinostat have reported improvements in behaviors relevant to DEP in animal models [24–35]. A first step is to measure *ASTN2* expression and protein function after treatment with each compound. The next question is whether any DEP-related effects involve *ASTN2*.

Our study has several limitations that warrant consideration when interpreting these findings. The sc-eQTL resource comprised 103 donors, limiting power to detect weaker associations. The initial screen applied a prespecified significance threshold (*P* < 5 × 10^-3^) across multiple genes, cell types and disorders. The risk of false positives from multiple testing remains despite support from MR, SMR and colocalization, as well as agreement between the cell- and tissue-level *ASTN2* associations. We analyzed ANX, BD, DEP and SCZ without stratifying by clinical subtype or illness course, limiting our ability to detect genetic associations specific to clinical subgroups. The genetic data came predominantly from populations of European ancestry, and generalizability to other ancestry groups remains to be assessed. The docking results are computational predictions, and experimental measurements are needed to assess binding and its functional consequences. Limited phenotype coverage and low frequencies of some coding variants also constrained the interpretation of the PheWAS results.

### 4.1. Conclusion

Integrating cerebellar cell-type gene expression data with genome-wide association data for four psychiatric disorders identified 13 associations involving five genes across ANX, BD, and DEP. Higher genetically predicted *ASTN2* expression was associated with lower odds of DEP across nine cerebellar cell types and in both bulk cerebellar datasets. The nine cell-type associations shared the same lead variant, and colocalization in the two bulk datasets was suggestive. These findings provide a genetic rationale for investigating cerebellar mechanisms in psychiatric disorders and identify *ASTN2* as a potential target for therapeutic research in DEP.

## Data availability

The cell type-specific eQTL summary statistics for the human cerebellar cortex are available on Zenodo (https://doi.org/10.5281/zenodo.15366365). The GTEx v8 cis-eQTL summary statistics for the cerebellum and cerebellar hemisphere are available through the GTEx Portal (https://gtexportal.org/home/datasets/). The SMR-formatted GTEx v8 cis-eQTL summary statistics for 49 tissues are available through the Yang Lab SMR resource (https://yanglab.westlake.edu.cn/software/smr/index.html). The FinnGen R13 GWAS summary statistics for anxiety disorders, bipolar disorder, depression, and schizophrenia are available for download through the FinnGen R13 portal (https://r13.finngen.fi/).

The SMR-formatted cis-eQTL summary statistics for 14 human cerebellar cell types are available on Zenodo (https://doi.org/10.5281/zenodo.24888161).

## Ethical approval and consent

This study was a secondary analysis of publicly available data. No additional ethical approval was required for the present analysis. Ethical approval and participant consent were obtained in the original studies, as applicable.

## CRediT authorship contribution statement

Zi-Feng Wei: Conceptualization, methodology, data curation, formal analysis, investigation, visualization, writing - original draft, and writing - review and editing. Jia-Pei Wuzhang: writing - review and editing. Yi-Ting Huang: writing - original draft.

All authors gave final approval and agree to be accountable for all aspects of the work.

